# Prevalence and Associated Factors of Hepatocellular Carcinoma Among Chronic Liver Disease Patients due to Hepatitis B and/or C at Jimma University Medical Centre, Ethiopia, 2025

**DOI:** 10.64898/2026.12.30.26371741

**Authors:** Temima Seman Muzeyin, Habtamu Yimer, Assefa Tola, Desta Bekele, Yenealem Gezahagn

## Abstract

**Background:** Hepatocellular carcinoma (HCC) is the third leading cause of cancer-related mortality worldwide, with a disproportionate burden in sub-Saharan Africa where chronic hepatitis B and C are endemic. In Ethiopia, despite antiviral therapy availability, late diagnosis and limited surveillance contribute to high mortality. Facility-level data on HCC burden among high-risk populations remain scarce, impeding evidence-based screening strategies.

**Objective:** This study aimed to determine the prevalence and factors associated with hepatocellular carcinoma among chronic liver disease patients due to HBV and/or HCV at Jimma University Medical Centre, Ethiopia, 2025.

**Methods:** A retrospective cross-sectional study was conducted at JUMC from June 1-30, 2025, reviewing records of chronic liver disease patients due to HBV and/or HCV registered between January 1, 2020, and December 30, 2024. From 2013 eligible records, 742 were selected via simple random sampling. Data were extracted using Kobo Collect and analyzed using SPSS version 26. Bivariate and multivariable logistic regression analyses identified factors associated with hepatocellular carcinoma. Variables with p < 0.25 in bivariate analysis entered the multivariable model. Adjusted odds ratios with 95% confidence intervals were computed; p < 0.05 was considered statistically significant.

**Results:** Of 742 records, 740 were included (99.7% response rate). Hepatocellular carcinoma prevalence among chronic liver disease patients due to HBV and/or HCV was 3.6% (95% CI: 2.5-4.9%). Family history of chronic liver disease (AOR = 5.19; 95% CI: 1.84-14.60), personal history of chronic liver disease (AOR = 4.36; 95% CI: 1.73-10.9), cirrhosis (AOR = 3.79; 95% CI: 1.38-10.4), khat chewing (AOR = 2.95; 95% CI: 1.08-8.10), smoking (AOR = 2.56; 95% CI: 1.03-6.39), and alcohol consumption (AOR = 2.91; 95% CI: 1.13-7.50) were the associated factors with HCC among CLD patients due to HBV and/or HCV at JUMC.

**Conclusion and Recommendations:** Hepatocellular carcinoma prevalence among chronic liver disease patients due to HBV and/or HCV was 3.6%. Family history of chronic liver disease, personal history of chronic liver disease, cirrhosis, khat chewing, smoking and alcohol consumption are the factors associated with HCC among CLD patients due to HBV and/or HCV at Jimma University Medical Center. Prioritize routine HCC surveillance for high-risk patients especially those with cirrhosis or a personal or family history of CLD and integrate cessation counseling for khat chewing, smoking, and alcohol use into routine clinical visits.

## Introduction

Hepatocellular carcinoma (HCC) is the most common primary malignancy of the liver, accounting for approximately 75%–85% of all primary liver cancers, and represents the third leading cause of cancer-related mortality worldwide, with over 830,000 deaths annually (1, 2). Globally, the majority of HCC cases are attributable to chronic infections with hepatitis B virus and hepatitis C virus , with an estimated 257 million people living with chronic HBV and 58 million with chronic HCV (3-5). In sub-Saharan Africa, age-standardized HCC incidence exceeds 7.4 per 100,000 population, and 5-year survival remains below 20% in most settings, largely due to late-stage presentation (2, 6).

In sub-Saharan Africa, HCC poses a severe public health burden, with age-standardized incidence exceeding 7.4 per 100,000 population and five-year survival remaining below 20% (2-6). Unlike in high-income countries, patients in this region typically present at younger, economically productive ages and at advanced, incurable stages (4-19). This poor prognosis reflects high endemicity of early-acquired chronic viral hepatitis compounded by weak screening infrastructure, limited diagnostic capacity, and restricted access to curative therapies (3, 4, 19).

In Ethiopia, viral hepatitis remains a major cause of morbidity and mortality, with adult HBV seroprevalence estimated at 6.9% in the general population, and viral etiologies accounting for 35.8% (HBV) and 22.5% (HCV) of CLD cases (5-8). Cirrhosis, high viral load, HIV co-infection, alcohol consumption, and smoking are established risk factors for HCC (1,8,9).

Prior multicenter research has examined the clinic pathological features and survival of Ethiopian HCC patients (7). However, these studies focused primarily on survival and treatment rather than on the burden of HCC within the at-risk CLD population. This study restricted its population to HBV- and/or HCV-related CLD because these viruses account for the majority of CLD cases in Ethiopia (6-7), and because etiology is routinely recorded at JUMC. Consequently, there is limited evidence specifically on the prevalence of HCC and its associated factors among CLD patients due to HBV and/or HCV at JUMC. Therefore, this study aimed to determine the prevalence of HCC and identify its associated factors among CLD patients due to HBV and/or HCV at JUMC, Ethiopia, from 2020 to 2024.

## Methods

### Study Setting and Period

This study was conducted at Jimma University Medical Center, a tertiary referral hospital in southwestern Ethiopia. It is a cancer treatment center serving approximately 15 million population in the catchment area. Jimma University Medical Center is manages around 1200 chronic liver disease patients annually and provides comprehensive diagnostic and integrated care for hepatocellular carcinoma. The Center is equipped with dedicated oncology and gastroenterology departments. The oncology unit currently comprises eight oncology nurses, three oncologists, three Medical Physician four Radiologist, and 16 medical residents, three GI Surgeons, two Pharmacists, and four gastroenterologists. The inpatient oncology ward has 28 beds. The source was obtained from the head of the JUMC oncology unit (figure 1). The hospital was selected for its referral role and the availability of detailed medical records suitable for retrospective research. The study was conducted from June 1 to June 30, 2025, using medical records of patients registered between January 1, 2020, and December 30, 2024. The authors had no access to information that could identify individual participants during or after data collection. All data were collected and analyzed in an anonymized form.

**Figure 1:**
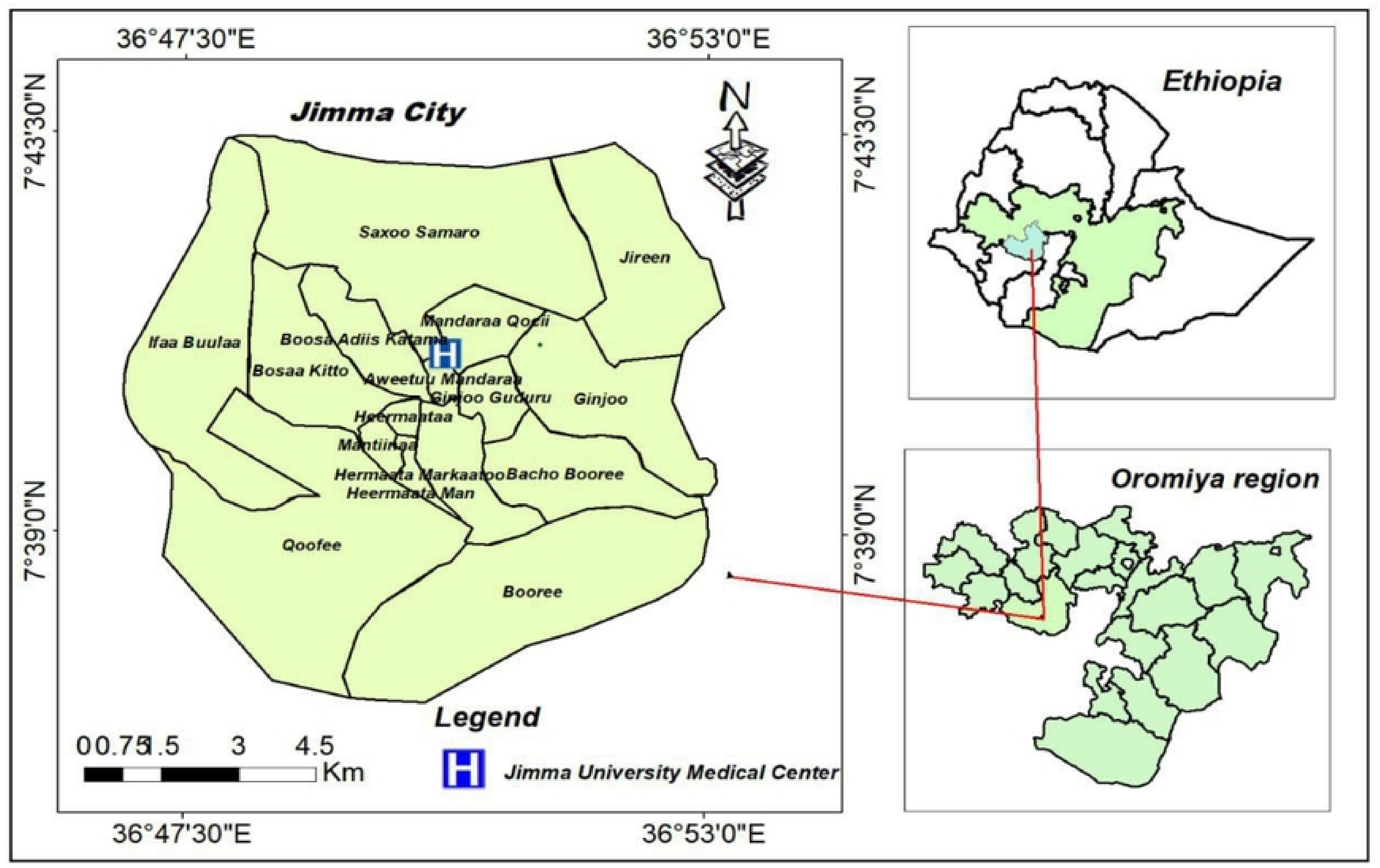
Map of Jimma city, Oromia Region, southwest Ethiopia, 2025 (https://data.humdata.org/dataset/cod-ab-eth)

### Study Design

A hospital-based retrospective cross-sectional study was conducted using patient medical records

### Population and eligibility criteria

#### Source population

All patients with chronic liver disease due to any etiology who received medical care at Jimma University Medical Center.

#### Study population

All patients with chronic liver disease due to confirmed hepatitis B virus and/or hepatitis C virus infection who received medical care at Jimma University Medical Center from 2020 to 2024.

#### Inclusion Criteria

Confirmed chronic liver disease patients due to HBV and/or HCV infection registered at JUMC from 2020-2024. Referred patients meeting these criteria were also included.

#### Exclusion Criteria

Chronic liver disease patients due to HBV and/or HCV infection with incomplete medical records or missing relevant data were excluded.

### Sample Size and Procedure

The sample size was calculated using Epi Info version 7.1, with the adjusted odds ratio(0.614) and percent exposed(32.2%) taken from previous studies (9, 15). Using the assumptions of 80% power, a 95% confidence interval and a 5% non-response rate, the calculation yielded a largest sample size estimate of 742 participants, which was selected as the final sample size (Table 1).

**Table 1:** Socio-demographic Characteristics of CLD patients due to Hepatitis B and/or C at Jimma University Medical Centre, Southwest Oromia, Ethiopia, 2025.

| **Characteristic** | **Frequency (n)** | **Percentage (%)** |
|---|---|---|
| Age (years) |  |  |
| <30 | 102 | 13.8 |
| 30–49 | 349 | 47.2 |
| ≥50 | 289 | 39.1 |
| Sex |  |  |
| Male | 416 | 56.2 |
| Female | 324 | 43.8 |
| Residence |  |  |
| Urban | 415 | 56.1 |
| Rural | 325 | 43.9 |

A sampling frame was constructed from the medical registration logbook of all confirmed chronic liver disease patients due to HBV and/or HCV registered at JUMC between January 1, 2020, and December 30, 2024, comprising 2013 eligible patients. Study participants were then selected using computer-generated simple random sampling.

### Data Collection instrument and Procedure

A structured data extraction tool was adapted from different literature sources (4-19). Four trained personnel (three BSc nurses and one laboratory technologist) extracted data from the medical records of chronic HBV and/or HCV patients registered at JUMC’s Gastroenterology and Oncology ward using the Kobo Collect mobile tool.

The tool captured sociodemographic variables: sex, age and residence. Clinical history factors: family history of CLD, past medical history of CLD and cirrhosis. Lifestyle factors: smoking, alcohol consumption, and khat chewing. Comorbidity variables: diabetes mellitus. Treatment-related variables: HBV antiviral therapy (nucleoside analogues), HCV treatment (direct-acting antivirals), viral load (HBV DNA, HCV RNA, and CD4 count for HIV-positive patients), and HAART use. HCC diagnostic parameters: laboratory results (HBV and/or HCV serology and liver function tests), imaging (ultrasound and CT), and histopathological biopsy results.

### Operational Definitions

#### Hepatocellular Carcinoma

Documented diagnosis in the medical record confirmed by imaging (CT/MRI showing arterial hyper-enhancement with venous washout), histopathology, or physician diagnosis referencing confirmatory results as recorded in the patient’s medical chart (22).

#### Chronic HBV Infection

Documented in medical records as HBsAg positivity for ≥6 months or physician diagnosis of chronic HBV infection supported by laboratory evidence (HBsAg positive) and consistent clinical features as recorded in the patient’s chart (18, 21).

#### Chronic HCV Infection

Documented in medical records as anti-HCV positivity with detectable HCV RNA or physician diagnosis of chronic HCV infection supported by laboratory evidence (anti-HCV positive) as recorded in the patient’s chart. A single positive anti-HCV without RNA confirmation was not accepted as definitive chronic infection (17).

#### Cirrhosis

Documented clinical diagnosis based on imaging findings (nodular liver surface, blunt edges, portal hypertension), FibroScan >12.5 kPa, histopathology, or physician diagnosis with supporting evidence as recorded in the medical record (32).

#### Family History of CLD

Documented history of CLD, cirrhosis, or liver cancer in first-degree relatives (parents, siblings, children) as recorded in the patient’s medical history (27, 28).

#### Past Medical History of CLD

Documented previous CLD diagnosed prior to the current episode of care as recorded in the patient’s medical record (28).

#### Tobacco Use

Categorized as “yes” if the medical record documented tobacco use (current/past/ever), and “no” if it explicitly documented “no tobacco use,” “non-smoker,” or “never use” as recorded in the patient’s chart (13, 14).

#### Alcohol Use

Categorized as “yes” if the medical record documented alcohol consumption (current/past/ever); “no” if it explicitly documented “no alcohol use” or “non-drinker/never use” as recorded in the patient’s chart (13, 14).

#### Khat Use

Categorized as “yes” if the medical record documented khat chewing (current/past/ever); “no” if it explicitly documented “no khat use,” “non-chewer,” or “never use” as recorded in the patient’s chart (14).

### Data Quality Control

In order to assure the quality of the data, a two-day training covering the study objectives, data extraction procedures, and ethical considerations was given to the data collectors. A pre-test was done on 37 records (5% of the sample) at St. Paul’s Hospital Millennium Medical College to ensure the validity, reliability, and consistency of the tool. After collecting the pretest data, each record was checked for any potential problems related to the data extraction tool, such as unclear, incomplete, or ambiguous variable definitions, particularly in the documentation of lifestyle factors (khat, alcohol, and smoking), and corrective measures were taken before the main data collection. The data collection process was closely checked for consistency and completeness.

### Data Analysis

Data collected with KoboToolbox were exported to SPSS version 26 and cleaned, coded and analyzed. Categorical variables were summarized as frequencies and percentages, while continuous variables were reported as means with standard deviations (± SD). Candidate variables with a p-value < 0.25 in bivariate binary logistic regression were entered into the multivariable binary logistic regression model. Model fit was assessed using the Hosmer-Lemeshow goodness-of-fit test (p=0.776) and multicollinearity was evaluated using variance inflation factors (all VIF<10). Adjusted odds ratios (AOR) with 95% confidence intervals were reported, and a p-value < 0.05 was considered statistically significant.

### Ethical Considerations

Ethical approval was obtained from the Jimma University IRB (Reference No. JUH/IRB/268/24), with permissions from JUMC’s Medical Director and department heads. Individual consent was waived due to the retrospective design and use of anonymized data. Records were anonymized using unique codes and stored securely, accessible only to the research team.

## RESULTS

A total of 742 patients with CLD due to HBV and/or HCV were identified, of whom 740 (99.7%) had complete records included in the analysis. The mean age of participants was 46.0 years (SD ± 12.47). Of the participants, 416 (56.2%) were male (Table 1).

### Patients Clinical Characteristics

Among the 740 patients with CLD due to hepatitis B and/or C, cirrhosis was present in 374(50.5%) and family history of CLD was reported by 62(8.4%) participants. Among the 27 HCC cases, 19 (70.3%) had Child-Pugh Class C (Table 2).

**Table 2:** Clinical and lifestyle Characteristics of CLD patients due to Hepatitis B and/or C at Jimma University Medical Centre, Southwest Oromia, Ethiopia, 2025.

| **Characteristic** | **Category** | **Frequency (n)** | **Percentage (%)** |
|---|---|---|---|
| Cirrhosis | Yes | 374 | 50.5 |
|  | No | 366 | 49.5 |
|  | Yes | 62 | 8.4 |
| Family History of CLD | No | 678 | 91.6 |
| Past Medical History of CLD | Yes | 106 | 14.3 |
|  | No | 634 | 85.7 |
| Stage of Hepatocellular Carcinoma | Class A | 3 | 11.1 |
|  | Class B | 5 | 18.5 |
|  | Class C | 19 | 70.3 |
| Smoking | Yes | 14 | 2.1 |
|  | No | 656 | 97.9 |
| Alcohol Consumption | Yes | 11 | 1.6 |
|  | No | 659 | 98.4 |
| Chewing Khat | Yes | 11 | 1.6 |
|  | No | 659 | 98.4 |

Prevalence of HCC among patients with CLD due to Hepatitis B and/or C

Among the 740 patients with CLD due to hepatitis B and/or C, 27 (3.6%; 95% CI: 2.5 to 5.0) were hepatocellular carcinoma patients. Among the 27 hepatocellular carcinoma patients, 26 (96.3%) were HBV-positive participants. Of these, 15(55.6%) were male, 21(77.8%) had cirrhosis, 16(59.3%) were khat chewers, 13(48.1%) were alcohol consumers, and 13 (48.1%) were smokers (Table 2).

### Trend of HCC Diagnoses among CLD patients due to HBV/and or C

When analyzed by year, the prevalence of HCC fluctuated across the five-year period. In 2020, 4 (3.3%) HCC cases were reported among 123 CLD patients. In 2021, 4(2.4%) cases were identified from 170 patients. In 2022, two cases (2.1%) occurred in 96 patients. In 2023, eleven cases (5.3%) were diagnosed among 209 patients. In 2024, six cases (4.2%) were recorded out of 142 patients (Figure 2).

**Figure 2:**
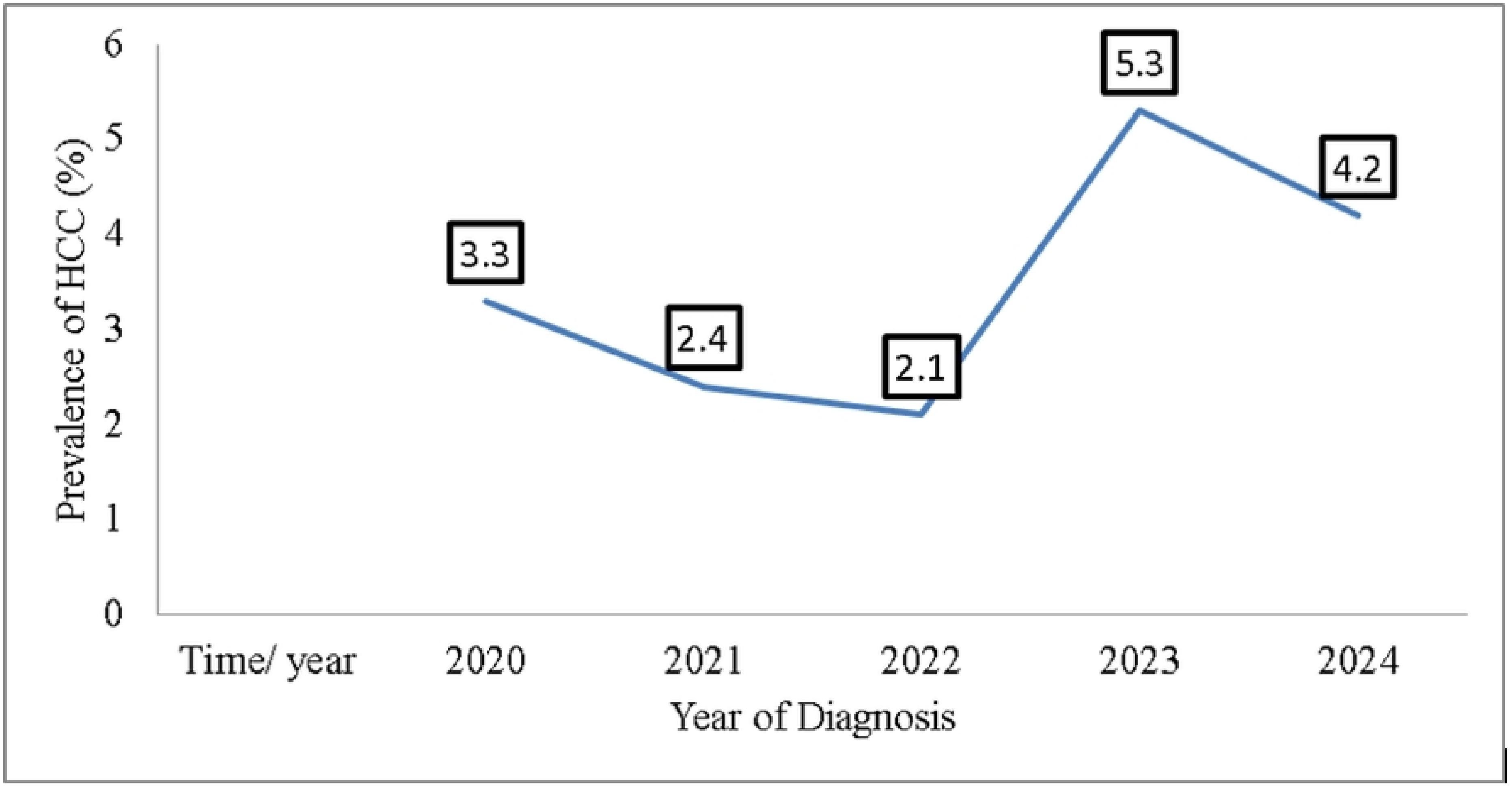
Trend of Hepatocellular Carcinoma (HCC) prevalence among CLD patients due to HBV and/or C receiving care by year at JUMC, Jimma, Oromia Region, Southwest Ethiopia, 2020-2024.

### Factors Associated with Hepatocellular Carcinoma

Bivariate logistic regression analyses identified eight candidate variables: age, family history of CLD, past medical history of CLD, hospitalization due to CLD, HIV status, cirrhosis, khat chewing, smoking, and alcohol consumption.

Multivariable logistic regression analysis identified six factors independently associated with hepatocellular carcinoma. The odds of hepatocellular carcinoma was 5.19 times higher for those with a family history of chronic liver disease compared with those without such a history (AOR=5.19; 95% CI: 1.84-14.60). Similarly, the odds of HCC was 4.36 times higher for individuals with a past medical history of CLD (AOR=4.36; 95% CI: 1.73-10.9) relative to those lacking past medical history of CLD. The likelihood of HCC was 3.79 times higher for those with cirrhosis versus those non-cirrhotic individuals (AOR=3.79; 95% CI: 1.38-10.4). Additionally, the odds of HCC was 2.95 times higher among khat chewers relative to those non-chewers (AOR=2.95; 95% CI: 1.08-8.10).

The odds of hepatocellular carcinoma was 2.91 times higher for those with alcohol consumption compared with non-consumers (AOR=2.91; 95% CI: 1.13-7.50). Having smokers, the odds of HCC was 2.56 times higher for smokers relative to non-smokers (AOR=2.56; 95% CI: 1.03-6.39) (Table 3).

**Table 3:** Bivariate and Multivariable Logistic Regression Analysis of Factors Associated with Hepatocellular Carcinoma among Chronic Liver Disease Patients due to Hepatitis B and/or C, JUMC, Ethiopia, 2025.

| **Variable** | **Category** | **Hepatocellular Carcinoma** |  | **COR (95% CI)** | **AOR (95% CI)** | **P-Value** |
|  |  | Yes | No |  |  |  |
|---|---|---|---|---|---|---|
| Age | <30 | 2 | 100 | 1 | 1 | - |
|  | 30–49 | 10 | 339 | 1.48(.318,6.84) | 1.21(.19-7.57) | 0.836 |
|  | ≥50 | 15 | 274 | 2.74(.615,12.2) | 1.71(.27-10.70) | 0.567 |
| Family History of CLD | Yes | 9 | 53 | 6.23(2.67,14.5) | 5.19 (1.84–14.60) | .002* |
|  | No | 18 | 660 | 1 | 1 |  |
| Past Medical History of CLD | Yes | 11 | 95 | 4.47(2.02,9.93) | 4.36 (1.73-10.98) | .002* |
|  | No | 16 | 618 | 1 | 1 |  |
| Hospitalization due to CLD | Yes | 8 | 115 | 2.19(.936,5.12) | 1.78(.62-5.04) | 0.278 |
|  | No | 19 | 598 | 1 | 1 |  |
| Patient with HIV | Yes | 3 | 11 | 7.98(2.09,30.5) | 5.18(.83-32.30) | 0.078 |
|  | No | 24 | 702 | 1 | 1 |  |
| Patient with cirrhosis | Yes | 21 | 353 | 3.57(1.42,8.95) | 3.79 (1.38-10.38) | .010* |
|  | No | 6 | 360 | 1 | 1 |  |
| Khat chewing | Yes | 16 | 174 | 4.51(2.05,9.89) | 2.95 (1.07-8.10) | 0.036* |
|  | No | 11 | 539 | 1 | 1 |  |
| Smoking | Yes | 13 | 109 | 5.15(2.35,11.3) | 2.56(1.03- 6.39) | 0.043* |
|  | No | 14 | 604 | 1 | 1 |  |
| Alcohol consumption | Yes | 14 | 108 | 6.03(2.76,13.2) | 2.91(1.13-7.50) | 0.027* |
|  | No | 13 | 605 | 1 | 1 |  |

Footnote: \* p < 0.05 indicates significant variables; \*p < 0.01 indicates highly significant variables; COR = Crude Odds Ratio; AOR = Adjusted Odds Ratio; 1 = reference category.

## Discussion

This study aimed to determine the prevalence of hepatocellular carcinoma and identify its associated factors among CLD patients due to hepatitis B and/or C virus infection at JUMC, southwest Ethiopia. The prevalence of HCC was 3.6% (95% CI: 2.3-5.0%). Family history of CLD, past medical history of CLD, cirrhosis, khat chewing, alcohol consumption, and smoking were independently associated with HCC. These findings address a critical evidence gap regarding HCC burden in this high-risk population and offer locally relevant data to inform screening protocols and clinical practice in southwestern Ethiopia.

The observed HCC prevalence of 3.6% closely aligns with the 3.8% prevalence reported in a European meta-analysis (23), suggesting that the burden observed here is plausible for a referral CLD population. However, our estimate is notably lower than reports from a major Ethiopian referral center (Tikur Anbessa Specialized Hospital) 12.5% (20, 22) and from Ayder Comprehensive Specialized Hospital in Mekelle (26). This discrepancy is likely attributable to methodological differences disease burden. The higher prevalence in the Tikur Anbessa study might reflect its role as a national oncology referral center, with systematic referral bias toward clinic serving the area, reported a higher HCC prevalence of 14.6% (26). However, unlike the previous study, that study employed a prospective design with active case ascertainment, which likely led to detected a greater early detection of HCC(18). In contrast, the present retrospective review relied on routine clinical evaluation without systematic screening, and this difference in study design explains the lower prevalence observed at JUMC.

Having a family history of CLD increased the odds of HCC, which was consistent with familial aggregation of HCC reported from China (29) and Korea (30) and aligns with a meta-analysis of studies from Europe and Asia showing that family history of liver cancer is independently associated with HCC regardless of hepatitis B/C infection (28). Genetic susceptibility, including variants in inflammation and carcinogenesis pathways, has been implicated in increased HCC risk (24, 25). Additionally, vertical transmission from mother to child accounts for a substantial proportion of chronic HBV infections, and this pattern of familial clustering likely explains the association observed in our study (26).

A past medical history of CLD was increase the odds of HCC, consistent with evidence that pre-existing liver injury elevates the long-term risk of malignant transformation (31). This aligns with the established paradigm that pre-existing liver injury, regardless of etiology, elevates long-term risk through repeated cycles of hepatocyte injury, inflammation, and regeneration (6, 10).

Similarly, cirrhosis increased the odds of HCC, consistent with the Ethiopian multicenter study in which cirrhosis was present in 58% of HCC patients and was identified as a primary risk factor (32), which aligns with the fact that cirrhosis sustains chronic inflammation, continuous hepatocyte regeneration, and oxidative stress, which together drive genetic damage and malignant transformation (23).

Having alcohol consumption was increase the odds of HCC, consistent with studies from Tikur Anbessa Specialized Hospital (22), and similar to a study from Yemen (11) and Tikur Anbessa Specialized Hospital (13). Alcohol is a recognized hepatocarcinogen that promotes liver injury through multiple mechanisms, including acetaldehyde-mediated DNA damage and oxidative stress (6, 10, 11).

Cigarette smoking increased the odds of HCC, consistent with findings from studies conducted in Iran (39), Mali (40) and Tikur Anbessa (22). Cigarettes contain polycyclic aromatic hydrocarbons and N-nitrosamines that are metabolized in the liver and may directly contribute to hepatocarcinogenesis (10). However, this finding differs from a study conducted in Uganda (41). The contrast is likely explained by differences in exposure prevalence: in this study, 48.1% of HCC cases were smokers, providing adequate power to detect an association, whereas in Uganda, only 5.1% of HCC cases were smokers (41). Khat chewing also likely increased the odds of HCC. This finding is biologically plausible given the hepatotoxic effects of khat (44).

### Limitations of the Study

This study has some limitations, as a cross-sectional study, it provides only a snapshot and cannot establish cause-and-effect or temporal order.

## Conclusion

Hepatocellular carcinoma prevalence among chronic liver disease patients due to HBV and/or HCV was 3.6%. Family history of chronic liver disease, personal history of chronic liver disease, cirrhosis, khat chewing, smoking and alcohol consumption are the factors associated with HCC among CLD patients due to HBV and/or HCV at Jimma University Medical Center. Prioritize routine HCC surveillance for high-risk patients especially those with cirrhosis or a personal or family history of CLD and integrate cessation counseling for khat chewing, smoking, and alcohol use into routine clinical visits. The Disease occurrence in this high-risk patient population is shaped by both underlying clinical liver disease history and modifiable behavioral exposures. These findings underscore the urgent need for systematic, risk-stratified HCC surveillance and routine behavioral cessation interventions within standard chronic liver disease care to improve early detection and patient outcomes.

### Recommendations

Based on the study findings, the following recommendations are made:

- Healthcare Facilities should integrate systematic collection of family history of CLD, personal history of CLD and cirrhosis into routine CLD care and provide six-monthly abdominal ultrasound and alpha-fetoprotein screening for high-risk patients.
- And clinicians incorporate brief, evidence-based behavioral counseling on cessation of khat chewing, smoking, and alcohol use into every clinical visit.
- Health Authorities should have to revise CLD management protocols to include the identified factors for risk stratification, expand diagnostic capacity for ultrasound and AFP testing, and implement culturally tailored community awareness campaigns targeting modifiable lifestyle factors.
- Future researchers explore longitudinal follow-up to assess HCC incidence over time to confirm causality.

## Data Availability

all relevant data supporting the finding of this study are available within and and its supporting information files.

## Acknowledgements

The authors thank Jimma University Institute of Health, Faculty of Public Health, Department of Epidemiology and Biostatistics for institutional support. We acknowledge the Ethiopian Field Epidemiology and Laboratory Training Program (EFELTP) for equipping the lead author with essential fieldwork and analytical skills. We sincerely thank the Medical Records Department staff at JUMC for their diligent organization and retrieval of patient charts, and all patients whose medical records were reviewed. We are grateful to the data collectors for their meticulous work in data extraction. We are grateful to our supervisors for their guidance and constructive feedback throughout the data collection process. Special thanks go to our families for their financial support and unwavering encouragement throughout this academic journey.

## Acronyms

AOR: Adjusted Odds Ratio
CI: Confidence Interval
CLD: Chronic Liver Disease
COR: Crude Odds Ratio
HBV: Hepatitis B Virus
HBsAg: Hepatitis B surface Antigen
HCC: Hepatocellular Carcinoma
HCV: Hepatitis C Virus
HIV: Human Immunodeficiency Virus
JUMC: Jimma University Medical Center
RNA: Ribonucleic Acid
SPSS: Statistical Package for Social Science

## Declarations

Consent for Publication: Not applicable.

## Availability of Data and Materials

The datasets generated and/or analyzed during the current study are available from the corresponding author upon reasonable request.

## Authors’ Contributions

TS: study concept and design, statistical analysis, and drafting of the manuscript; HY: provided support for manuscript revision; AT: provided support for manuscript revision; DB: statistical analysis and critical revision of the manuscript; YG: study supervision and critical revision of the manuscript. All authors read and approved the final manuscript.

